# Psychometric Properties of the French Short Form of the Cognitive Emotion Regulation Questionnaire

**DOI:** 10.64898/2026.12.14.26370496

**Authors:** Clarisse Grados, Gábor Orosz, Maxime Gignon, Mathieu Hainselin

## Abstract

Cognitive emotion regulation strategies are associated with symptoms of depression and anxiety among university students; however, no validated French short-form instrument is currently available for brief survey assessment. This study evaluated the psychometric properties of the French version of the Cognitive Emotion Regulation Questionnaire–Short Form (CERQ-Short) in a sample of 465 university students (medical and health sciences students, n = 237; psychology, n = 228; 81.1% women; M age = 18.6 years, SD = 3.0).

We conducted an exploratory factor analysis (EFA; ML estimator, oblimin rotation) on the original 18 items questionnaire, followed by a confirmatory factor analysis (CFA; MLR estimator). Internal consistency was estimated with Cronbach’s α and Spearman – Brown ρ. Scalar measurement invariance was tested across academic majors. The nine-factor oblique structure replicated with a very good model fit. Internal consistencies were borderline or acceptable for seven of nine subscales (mean α = .69). Convergent validity was high (r = .84– .93). Catastrophizing and Self-blame were the strongest predictors of depression (R^2^ = .33) and anxiety (R^2^ = .25). Scalar invariance was supported across academic majors. The French CERQ-short demonstrates adequate psychometric properties and structural validity for research involving French-speaking university students.

## Introduction

Cognitive emotion regulation strategies, defined as the deliberate cognitive processes used to manage the emotional impact of adverse events, have been consistently associated with symptoms of depression and anxiety across cultures, age groups, and clinical populations (1–3). Their assessment is therefore important for both research and clinical practice. At the same time, the time constraints of single and multi-measure protocols and large-scale surveys create a need for brief and yet psychometrically reliable instruments (4). This issue is particularly relevant among university student, especially those in health-related programs, who face increased developmental vulnerability, substantial academic pressure, high cognitive demands, and early clinical exposure, in whom prevalence rates of 28–34% for depression and 26–31% for anxiety have been reported (5–8).

The Cognitive Emotion Regulation Questionnaire (CERQ) (9) operationalizes these strategies across nine conceptually distinct dimensions: self-blame, acceptance, rumination, positive refocusing, refocus on planning, positive reappraisal, putting into perspective, catastrophizing, and other blame. A validated French version of the 36-item CERQ is available (10). An anglophone short form was subsequently developed, retaining two items per subscale (11). This 18-item version has since been validated in Norwegian (12), Italian (13), and Brazilian Portuguese samples (14). Importantly, the CERQ-Short retains all nine theoretically derived cognitive emotion regulation strategies assessed by the original instrument. This allows researchers to examine strategy-specific associations with psychological outcomes while substantially reducing administration time. However, no validated French short form is currently available. In multi-measure clinical protocols, especially in longitudinal intervention studies, questionnaire length can substantially increase respondent burden and contribute to participant attrition (4). A psychometrically sound short form would expand opportunities for cross-cultural research while providing a practical alternative to the full CERQ-36 in settings where assessment time is limited. Reducing questionnaire length may also decrease missing data and respondent fatigue, particularly in longitudinal studies where repeated assessments are required. The present study examines the psychometric properties of the French Cognitive Emotion Regulation Questionnaire–Short Form (CERQ-short-Fr) in a sample of 465 university students. Four hypotheses were tested. First, we expected the original nine-factor structure proposed by Garnefski and Kraaij (2006) to show an acceptable-to-excellent fit in CFA (H1). Second, we expected internal consistency to reach the acceptable threshold (≥ .60) for at least seven of the nine subscales (H2). Third, CERQ-short subscales were expected to correlate strongly with their corresponding CERQ-36 subscales (r> .80; H3). Finally, maladaptive strategies were expected to be positively associated with symptoms of depression and anxiety (H4).

## Materials and Method

### Participants

We included 469 participants with a complete, consented submission on LimeSurvey®. The final analytic sample comprised 465 French university students. These data were collected as part of a broader research project examining psychological adjustment during the transition to university, conducted within a wise-intervention feasibility framework aimed at improving student mental health (15). Only the variables relevant to the present psychometric validation of the CERQ-short are reported here. Table 1 presents sample characteristics.

**Table 1.**
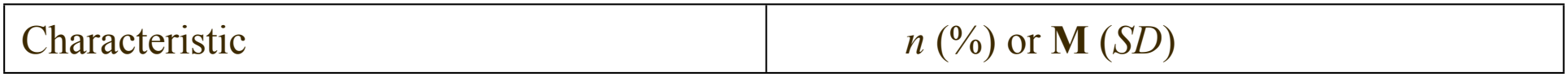
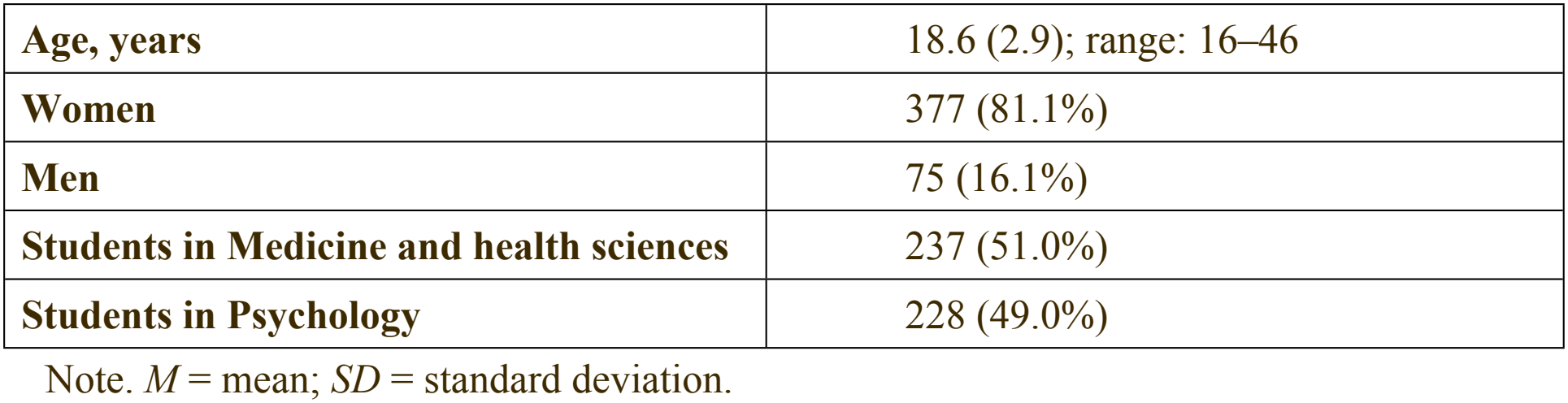
Sample characteristics (*N* = 465).

| Characteristic | *n* (%) or **M** (*SD*) |
|---|---|
| **Age, years** | 18.6 (2.9); range: 16–46 |
| **Women** | 377 (81.1%) |
| **Men** | 75 (16.1%) |
| **Students in Medicine and health sciences** | 237 (51.0%) |
| **Students in Psychology** | 228 (49.0%) |

Note. *M* = mean; *SD* = standard deviation.

### Measures

#### Cognitive Emotion Regulation Questionnaire (CERQ) (9)

This 36-item self-report instrument measures nine cognitive emotion regulation strategies (self-blame, acceptance, rumination, positive refocusing, refocus on planning, positive reappraisal, putting into perspective, catastrophizing, and other-blame). Each subscale consists of four items rated on a five-point Likert scale (1 = *almost never* to 5 = *almost always*; subscale range: 4–20). The French translation (10) was used as the item pool. CERQ-short. The 18-item short form was used as the item pool.

#### CERQ-short

The 18-item short form (11) retains two items per subscale (range 2–10), selected following the original derivation procedure retains two items per subscale (range 2–10), selected following the original derivation procedure.

#### Patient Health Questionnaire-9 (PHQ-9)

Depressive symptom severity was assessed with the PHQ-9 (16), a nine-item measure scored 0–3 per item (total: 0–27; score ≥ 10 indicates moderate-to-severe depression). In the present sample: *M* = 10.37 (*SD* = 5.83), *α* = .84.

#### Generalized Anxiety Disorder-7 (GAD-7)

Anxiety symptoms were assessed with the GAD-7 (17) Anxiety symptoms were assessed with the GAD-7, a seven-item measure scored 0–3 per item (total: 0–21; score ≥ 10 indicates moderate-to-severe anxiety). In the present sample: *M* = 10.26 (*SD* = 5.89), *α* = .90).

### Procedure

Participants were recruited between 09-01-2025 to 09-25-2025 at the end of in-person lectures. Participation was voluntary and anonymous. Ethics approval was received from the Ethics Committee for Non-intervention Research, Reference: 2026-01-3 (2025-07-5)/2025-68. All questionnaires were administered in French through the LimeSurvey® platform. The form of consent was in written form.

Items for the Cognitive Emotion Regulation Questionnaire short (CERQ-short) were first selected from the full Cognitive Emotion Regulation Questionnaire (CERQ-36) responses by retaining, for each subscale, the two items with the highest item-total correlations (18).

Confirmatory factor analysis (CFA; MLR estimator, oblique factors) then tested whether the nine-factor structure fits the data. Although the EFA and CFA were conducted on the same sample (a limitation inherent to single-sample validation designs) they serve distinct purposes: the EFA replicates the original exploratory solution, while the CFA tests the a priori structure. This design is consistent with previous Cognitive Emotion Regulation Questionnaire-short (CERQ-short) validations (12–14) and we retain the Garnefski and Kraaij (3) item selection for international comparability.

We evaluated item distributions for univariate normality to justify the subsequent use of maximum likelihood (*ML*) estimation (*all* |*skewness*| ≤ 1.56, *all* |*kurtosis*| ≤ 2.59; S2 Table), supporting *ML* estimation for the *EFA*. The *MLR* estimator (Satorra-Bentler robust corrections) was applied to the *CFA* to obtain robust standard errors, confidence intervals, and fit indices; *lavaan:efa* (v. 0.6-20) defaults to ML for exploratory analyses regardless of the estimator argument (19). Model fit was evaluated using *χ*^*2*^, *CFI* (≥ .95), *TLI* (≥ .95), *RMSEA* (≤ .06), and *SRMR* (≤ .08) (20). Convergent validity was assessed via Pearson correlations with 95% *CIs* between Cognitive Emotion Regulation Questionnaire (CERQ) short and 36 items subscale scores.

Criterion-related validity was evaluated through Pearson correlations and simultaneous multiple regressions; *VIF*s were computed to check multicollinearity. Measurement invariance was tested across academic majors (medicine/health sciences, *n* = 237; psychology, *n* = 228) using configural, metric, and scalar models (*ΔCFI* ≤ −.010) (21). Tucker congruence coefficients (22) were computed as a descriptive sex-based complement given the imbalance (men: *n* = 75). All analyses were conducted in R (version 4.5.1) using the *lavaan, psych and semTools* packages.

## Results

### Reliability and descriptive statistics

Subscale means ranged from 3.61 (*SD* = 1.63; Other-blame) to 7.19 (*SD* = 1.99; Positive reappraisal). Reliability coefficients are presented in Table 2. Cronbach’s *α* ranged from .58 (Positive reappraisal) to .79 (Catastrophizing). Spearman – Brown coefficients (*ρ*) closely mirrored *α* (range: .58–.79). McDonald’s ω replicated α closely across all subscales (23). Seven of nine subscales met the acceptable threshold of .60 (Nunnally, 1978). Positive reappraisal (*α* = *ρ* = .58) and Putting into perspective (*α = ρ* = .59) remained below the threshold, reflecting the inherent reliability ceiling of two-item subscales.

**Table 2.** Reliability coefficients and descriptive statistics for the French Cognitive Emotion Regulation Questionnaire-Short CERQ-short subscales (*N* = 465).

| **Subscale** | ***M*** | ***SD*** | ***α* G&K** | ***α* FR** | ***ρ* SB** | ***ω* FR** | **Min** | **Max** |
|---|---|---|---|---|---|---|---|---|
| **Self-blame** | 5.50 | 2.23 | .68 | .79 | .79 | .79 | 2 | 10 |
| **Acceptance** | 6.89 | 1.99 | .73 | .69 | .69 | .69 | 2 | 10 |
| **Rumination** | 6.93 | 2.22 | .79 | .73 | .73 | .73 | 2 | 10 |
| **Positive refocusing** | 4.99 | 2.11 | .80 | .68 | .68 | .75 | 2 | 10 |
| **Refocus on planning** | 6.66 | 2.08 | .79 | .65 | .65 | .66 | 2 | 10 |
| **Positive reappraisal** | 7.19 | 1.99 | .81 | .58a | .58a | .58a | 2 | 10 |
| **Putting into perspective** | 6.75 | 1.97 | .79 | .59a | .59a | .61a | 2 | 10 |
| **Catastrophizing** | 4.55 | 2.19 | .81 | .79 | .79 | .79 | 2 | 10 |
| **Other-blame** | 3.61 | 1.63 | .77 | .76 | .76 | .76 | 2 | 10 |

*M* = mean; *SD* = standard deviation. *α* G&K = Cronbach’s alpha in the original Dutch validation (11); *α* FR = Cronbach’s alpha, present sample; *ρ* SB = Spearman – Brown coefficient (18); *ω* FR = McDonald’s omega (compRelSEM, semTools). Subscale scores range from 2 to 10. <sup>a</sup> below acceptable threshold of .60.

### Factor structure

The 18-item correlation matrix was factorable (*KMO* = .728; Bartlett’s χ^2^(153) = 2268.81, *p* <.001). Although parallel analysis suggested retaining seven factors, he seven-factor solution was not readily interpretable, as one factor combined conceptually distinct strategies with loadings of opposite signs. The nine-factor solution was therefore retained, consistent with the theoretical structure of the Garnefski and Kraaij instrument and the approach adopted across published validations (12–14). The *EFA (ML, oblimin*) accounted for 62.8% of the total variance. Each item is loaded primarily on its expected factor; item 32 (Refocus on planning) showed its highest loading on the positive reappraisal factor (*λ* = .37) with a secondary cross-loading on the refocus on planning factor (*λ* = .30), a pattern expected in two-indicator designs.

Four items yielded Heywood-case loadings (≥ 1.00) in the *EFA* (items 18, 22, 23, 25), reflecting local dependency in highly homogeneous two-indicator factors, an expected artefact of the two-indicator structure that does not affect *CFA* estimates. Crucially, no Heywood cases were observed in the CFA: all 18 residual variances were strictly positive (range: .075–.716), confirming a proper solution. This distinction between EFA Heywood cases and CFA propriety is important: the former reflects item redundancy within two-indicator factors; the latter determines whether the structural model is admissible.

The nine-factor oblique CFA demonstrated very good fit: *χ*^*2*^(99) = 119.84, *p* = .076, *CFI* = .989, *TLI* = .983, *RMSEA* = .023 [95% *CI*: .000, .036], *SRMR* = .033. All standardized factor loadings were significant (*p* <.001), ranging from .53 to .96. With two indicators per factor, each subscale is locally just identified and contributes no within-factor degrees of freedom; the very good global fit, therefore, primarily reflects the well-recovered nine-factor pattern of relations among the subscales. H1 is supported. Factor loadings, communalities, and factor intercorrelations are presented in Table 3.

**Table 3.** *EFA* factor loadings, communalities, *CFA* standardized loadings, and factor intercorrelations for the French Cognitive Emotion Regulation Questionnaire-Short CERQ-short (*N* = 465).

| **Subscale** | **Item** | **λ EFA** | ***h<sup>2</sup>*** | ***λ CFA*** | ***SE*** | ***95% CI*** |
|---|---|---|---|---|---|---|
| **Self-blame** | 10 | .864 | .751 | .814 | .047 | [.721, .907] |
|  | 28 | .729 | .602 | .806 | .041 | [.726, .886] |
| **Acceptance** | 2 | .868 | .749 | .691 | .057 | [.580, .803] |
|  | 11 | .551 | .467 | .757 | .058 | [.642, .871] |
| **Rumination** | 3 | .817 | .672 | .714 | .038 | [.640, .788] |
|  | 12 | .559 | .539 | .800 | .034 | [.733, .867] |
| **Positive refocusing** | 13 | .479 | .338 | .962 | .185 | [.599, 1.326] |
|  | 22 | 1.004b | 1.000b | .370 | .114 | [.309, .757] |
| **Refocus on planning** | 23 | 1.001b | 1.000b | .671 | .053 | [.567, .775] |
|  | 32 | .533 | .368 | .725 | .047 | [.632, .817] |
| **Positive reappraisal** | 6 | .583 | .430 | .665 | .050 | [.567, .763] |
|  | 15 | .586 | .399 | .618 | .044 | [.531, .705] |
| **Putting into perspective** | 25 | 1.002b | 1.000b | .745 | .058 | [.632, .859] |
|  | 34 | .324 | .230 | .563 | .054 | [.458, .669] |
| **Catastrophizing** | 17 | .853 | .712 | .794 | .031 | [.733, .855] |
|  | 35 | .717 | .629 | .825 | .027 | [.772, .878] |
| **Other-blame** | 18 | 1.006b | 1.000b | .792 | .065 | [.664, .919] |
|  | 36 | .578 | .417 | .777 | .063 | [.653, .900] |

Notes. All CFA loadings *p* <.001. <sup>b</sup> Heywood case in the EFA (loading ≥ 1.00); expected when two indicators per factor are strongly correlated, producing near-zero unique variance. The wide *CI* for item 13 reflects the instability inherent in two-indicator factors; the point estimate and residual variance remained admissible. All 18 *CFA* residual variances were strictly positive (range: .075–.716), confirming no Heywood cases in the *CFA* itself. \**p* <.05. \*\*\**p* <.001.

### Subscale intercorrelations

*CFA* factor intercorrelations are presented in Table 3. The mean interfactor correlation was *r* = .17, ranging from −.30 (Catastrophizing and Putting into perspective) to .70 (Refocus on planning – Positive reappraisal), see Table 4.

**Table 4.** CFA factor intercorrelations for the French Cognitive Emotion Regulation Questionnaire-Short (CERQ-short) (standardized estimates, *N* = 465).

| **Subscale** | **1** | **2** | **3** | **4** | **5** | **6** | **7** | **8** |
|---|---|---|---|---|---|---|---|---|
| **1. Self-blame** | — |  |  |  |  |  |  |  |
| **2. Acceptance** | .14 | — |  |  |  |  |  |  |
| **3. Rumination** | .51*** | .15 | — |  |  |  |  |  |
| **4. Positive refocusing** | .01 | .27*** | .12 | — |  |  |  |  |
| **5. Refocus on planning** | .07 | .37*** | .13 | .24** | — |  |  |  |
| **6. Positive reappraisal** | −.18* | .49*** | .03 | .27*** | .71*** | — |  |  |
| **7. Putting into perspective** | .07 | .51*** | −.11 | .23* | .44*** | .45*** | — |  |
| **8. Catastrophizing** | .44*** | −.04 | .69*** | .10 | −.10 | −.12 | −.30*** | — |
| **9. Other blame** | .13 | .07 | .35*** | .00 | .06 | −.08 | −.05 | .38*** |

Standardized estimates from the nine-factor oblique *CFA (MLR estimator)*. Lower triangle shown. No correction for multiple comparisons was applied; intercorrelations are reported descriptively to characterize the nomological structure of the instrument. \**p* <.05. \*\**p* <.01. \*\*\**p* <.001.

### Criterion-related and convergent validity

Correlations between CERQ-short and CERQ-36 corresponding subscale scores were high and significant (*r* = .84–.93, all *p* <.001), confirming convergent validity (S6 Table). H3 is supported.

Criterion-related validity associations with Patient Health Questionnaire-9 (PHQ-9) and Generalized Anxiety Disorder-7 (GAD-7) followed the theoretically expected pattern. Multicollinearity was not a concern in either regression model: variance inflation factors ranged from 1.09 to 1.61 (all tolerances> .62), and the largest inter-predictor correlation was *r* = .52 (Rumination – Catastrophizing; full diagnostics in S3 Table). Simultaneous regressions explained 32.7% of variance in Patient Health Questionnaire-9 (PHQ-9) *(F(9, 455)* = 24.61, *p* <.001) and 25.2% in Generalized Anxiety Disorder-7 (GAD-7) (*F(9, 455)* = 17.06, *p* <.001). Catastrophizing (*β* = .30 PHQ; .31 GAD) and Self-blame (*β* = .23 PHQ; .20 GAD) were the strongest unique predictors. Positive reappraisal predicted depression negatively (*β* = −.11, *p* = .017) but not anxiety (*β* = −.02, *p* = .615), consistent with the specificity of this strategy for depressive symptoms (1). Putting into perspective showed neither a significant bivariate association with depressive symptoms (*r* = −.02) nor a significant unique contribution in the regression (*β* = .08, *p* = .076), indicating that this subscale does not meaningfully predict depression in either direction once the other strategies are accounted for. H4 is partially supported. Results are presented in Table 5.

**Table 5.** Bivariate correlations, convergent validity, and regression coefficients predicting Patient Health Questionnaire-9 (PHQ-9) and Generalized Anxiety Disorder-7 (GAD-7) from French Cognitive Emotion Regulation Questionnaire-Short (CERQ-short-Fr) subscales (*N* = 465).

| **Subscale** | ***r* PHQ** | **95% *CI*** | ***β* PHQ** | ***r* GAD** | **95*% CI*** | ***β* GAD** |
|---|---|---|---|---|---|---|
| **Self-blame** | .42*** | [.34, .49] | .234*** | .36*** | [.27, .43] | .204*** |
| **Acceptance** | .07 | [−.02, .16] | .062 | .01 | [−.08, .10] | −.016 |
| **Rumination** | .40*** | [.32, .48] | .165*** | .35*** | [.27, .43] | .115* |
| **Positive refocusing** | −.04 | [−.13, .05] | −.039 | .01 | [−.08, .10] | .012 |
| **Refocus on planning** | −.07 | [−.16, .02] | −.067 | −.03 | [−.12, .07] | −.022 |
| **Positive reappraisal** | −.15** | [−.24, −.06] | −.108* | −.07 | [−.16, .02] | −.024 |
| **Putting into perspective** | −.02 | [−.11, .07] | .078 | −.07 | [−.16, .03] | .022 |
| **Catastrophizing** | .46*** | [.38, .53] | .303*** | .44*** | [.37, .51] | .305*** |
| **Other blame** | .15** | [.06, .24] | −.009 | .16*** | [.07, .25] | .024 |
| **R²** | .324*** |  |  | .255*** |  |  |

Note. *r* PHQ/GAD = Pearson correlation with PHQ-9/GAD-7. *β* = standardized regression coefficient. *95% CI* on *B* (unstandardized). Convergent validity: *r* with corresponding CERQ-36 subscale: range .84–.93, all *p* <.001. *VIFs*: range 1.09–1.61, minimum tolerance = .62. *p*\* <.10. \*\**p* <.05. \*\*\**p* <.001.

### Measurement Invariance

As the 81% female (*n* = 377) split means a sex-based invariance test is underpowered in the male group (*n* = 75), we used the natural grouping Medicine vs. Psychology to test measurement invariance. Scalar invariance was supported across academic majors (medicine/health sciences: *n* = 237; psychology: *n* = 228). The configural model demonstrated acceptable fit (*CFI* = .972, *RMSEA* = .036). Metric invariance was supported (*ΔCFI* = −.003, *Δχ*^*1*^(9) = 4.37, *p* = .885); scalar invariance was additionally supported (*ΔCFI* = .000, Δχ^2^(9) = 8.90, *p* = .447), permitting latent mean comparisons across academic majors. Full results are in S4 Table. Tucker congruence across sex yielded excellent congruence for seven of nine subscales (*rc* ≥ .95), acceptable for other-blame (*rc* = .930), and insufficient for Positive refocusing (*rc* = .834; S5 Table), the latter likely reflecting instability due to the small male subsample (*n* = 75).

## Discussion

The present study evaluated whether the CERQ-short could serve as a psychometrically reliable instrument for French-speaking university students. Overall, the findings provide converging evidence that the French CERQ-Short preserves the factorial structure and external validity of the original instrument while substantially reducing administration time. The nine-factor structure replicated with very good fit, convergent validity with the full CERQ-36 was high across all nine subscales, and the expected associations with symptoms of depression and anxiety were observed. Scalar measurement invariance held across academic programs, supporting meaningful comparisons of latent means between medical and psychology students. Two subscales, Positive reappraisal and Putting into perspective, showed internal consistency below the conventional threshold; this pattern has been reported in Norwegian, Italian, and Brazilian Portuguese adaptations as well, and likely reflects the constraints of two-item measurement rather than a weakness specific to the French version. Taken together, these results suggest that the French CERQ-short is a viable option for researchers who need a brief, theory-grounded measure of cognitive emotion regulation, particularly in multi-measure survey designs where questionnaire length is a practical concern. Given the high prevalence of symptoms of depression and anxiety among university students, particularly those enrolled in health-related programs, the availability of a brief multidimensional measure may facilitate the routine assessment of cognitive emotion regulation in both observational and intervention research.

### Factor structure

The nine-factor structure (H1) was replicated with a very good fit. The very good global indices partly reflect the sparse two-indicator-per-factor structure, which yields locally just-identified factors and limits within-subscale diagnostic sensitivity; this is an intrinsic feature of the abbreviated Cognitive Emotion Regulation Questionnaire Short (CERQ-short), not a limitation specific to the French version. This artefact is an intrinsic feature of the two-indicator-per-factor design of the CERQ-short (3). The pattern of factor intercorrelations replicated the nomological structure of Garnefski and Kraaij (2006) (3).

### Internal consistency

H2 was partially supported. The Spearman – Brown coefficient closely tracked α across all subscales, confirming approximately parallel items within each pair. The reliability reduction for Positive reappraisals and Putting into perspective is an expected consequence of item reduction. The Garnefski and Kraaij item selection is retained for international comparability.

Criterion validity. H3 was fully supported. H4 was partially supported. The asymmetric effect of Positive reappraisal (significant for depression but not anxiety) is consistent with its specific role in moderating negative self-referential processing (1,24). Putting into perspective showed neither a significant bivariate association nor a significant unique contribution to PHQ-9 scores (*r* = −.03; *β* = .08, *p* = .076), indicating that, once the other strategies are accounted for, this subscale does not meaningfully predict depressive symptoms in either direction.

### Measurement invariance

Scalar measurement invariance across medical and psychology students is a substantive finding, it supports meaningful comparisons of latent means between these groups.

### Limitations

Several limitations should be considered when interpreting these findings. The sample was drawn from two academic programs at a single French university, which may limit the generalizability of the results broader French-speaking population. The overrepresentation of women (81.1%) warrants attention, as sex differences in emotion regulation may influence subscale intercorrelations and regression coefficients. The marked sex imbalance also precluded a sufficiently powered evaluation of measurement invariance across sex. Because *EFA* and *CFA* were conducted using the same sample, cross-validation in an independent French sample remains a priority. Test-retest data are not yet available, leaving temporal stability uncharacterized. Finally, the use of a student sample may have restricted the variance of adaptive strategies, potentially attenuating their associations with mental health outcomes. The subsequent data-collection wave of the intervention program will provide an opportunity to examine longitudinal measurement invariance and estimate test–retest reliability.

## Conclusion

The French CERQ-short demonstrates adequate psychometric properties for use in research with French-speaking university students. It provides a practical, theory-grounded alternative to the full CERQ-36 in contexts where brevity is a constraint. Future research should extend its validation to clinical participations, community adult samples, and adolescents, and include test-retest data to document temporal stability. The French CERQ-Short may be particularly useful for large cohort studies, longitudinal intervention trials, and university mental health research, where assessment time is limited and multiple constructs are assessed simultaneously.

## Data Availability

1. The minimal data set and accompanying code, where generated is available at OSF via https://doi.org/10.17605/OSF.IO/K5F38

## Supporting information

**S1 Table 6**. Variance inflation factors (*VIF*) for the criterion validity regressions. *VIF* values for each CERQ-short subscale in the simultaneous multiple regressions predicting PHQ-9 and GAD-7 scores.

**S2 Table 7**. Convergent validity: correlations between CERQ-short and CERQ-36 corresponding subscales. Pearson correlations, 95% confidence intervals, and *p*-values for each of the nine subscales.

**S3 Table 8**. Measurement invariance across academic major (medicine/health sciences vs. psychology). Fit indices (*CFI, RMSEA*) for the configural, metric, and scalar models, and scaled chi-square difference tests between successive models.

**S4 Table 9**. Tucker’s congruence coefficients across sex. Congruence coefficients for each of the nine CERQ-short subscales, comparing standardized factor loadings estimated separately in men and women.

